# Fast α-synuclein seeding kinetics and amyloid-β co-pathology predict accelerated cognitive decline in Parkinson’s Disease: A Cross-Sectional and Longitudinal Analysis

**DOI:** 10.64898/2026.12.07.26369817

**Authors:** Mahsa Zeynali, Bin Xiao, Jien Hien Ng, Siyu Zhang, Adeline Su Lin Ng, Seyed Ehsan Saffari, Louis CS Tan, Eng-King Tan, Xiao Deng

## Abstract

**Background:** Parkinson’s disease (PD) heterogeneity may stem from interactions between α-synuclein aggregation and Alzheimer’s disease (AD) co-pathologies. Quantitative kinetic measures from cerebrospinal fluid (CSF) α-synuclein seed amplification assays (SAAs), such as time to threshold (TTT), may capture biologically meaningful variation beyond binary positivity. However, the relationship between SAA-derived kinetics and AD biomarkers in PD remains unclear. We investigated cross-sectional and longitudinal associations between TTT and AD biomarkers in PD. We also assessed whether any novel biomarker-based PD subtype shows more severe progression.

**Methods:** Baseline CSF AD biomarkers (Aβ42, Aβ40, t-tau, p-tau181) were compared across SAA qualitative (positive/negative) and quantitative (Fast/Slow TTT) groups. Linear mixed models were used to evaluate the longitudinal changes in AD biomarkers across SAA quantitative groups and disease trajectories for the potentially biological PD subtype.

**Findings:** Among 931 idiopathic PD patients (Projects 125 and 159, n = 510; Project 283, n = 890) from the PPMI cohort, lower Aβ42, Aβ40, t-tau, and p-tau181 levels were significantly associated with the fast TTT group (all ORs<1, p<0.05). These biomarkers remained significantly lower in the fast TTT group across all available follow-up visits. Clinically, the subgroup with simultaneous Aβ positivity and fast TTT showed a significantly steeper decline in MoCA scores than the Aβ-positive/slow TTT group over 10 years of follow-up (−0.34 vs - 0.18 points/year, p=0.016).

**Interpretation:** Fast α-synuclein seeding kinetics in PD were significantly associated with Aβ positivity. This may help identify a potentially distinct biological PD subtype with concurrent fast TTT and Aβ positivity that predicts aggressive cognitive decline over 10 years, supporting biomarker-based stratification for precision medicine.

## Background

Parkinson disease (PD) is the second most common neurodegenerative disorder globally, with the number of affected individuals projected to reach 25.2 million by 2050 (1). Clinically, PD exhibits substantial heterogeneity across motor and non-motor domains, suggesting the involvement of distinct underlying biological mechanisms. The misfolding and aggregation of alpha-synuclein (α-synuclein), leading to the formation of Lewy bodies and Lewy neurites, represent the core neuropathological hallmark of PD (2). Increasing evidence from neuropathological, preclinical, and translational studies suggests that α-synuclein pathology may interact synergistically with Alzheimer’s disease (AD) pathologies, particularly extracellular neuritic amyloid-β (Aβ) plaques and intracellular neurofibrillary tangles composed of hyperphosphorylated tau (3). Such synergistic interactions may exacerbate the overall pathological burden, contributing to greater clinical severity (4, 5).

The emergence of the cerebrospinal fluid (CSF) α-synuclein seed amplification assay (SAA) (6) has enabled the in vitro detection of misfolded α-synuclein aggregates with high diagnostic accuracy (7, 8). While a significant association between CSF α-synuclein SAA positivity and Aβ levels has been observed in AD cohorts (9) and a biomarker-defined subgroup based on concurrent SAA positivity and Aβ positivity has been shown to predict cognitive decline and dementia risk in PD (10), these relationships remain incompletely characterized.

Crucially, qualitative SAA status (positivity versus negativity) is a binary measure that does not fully capture the biological heterogeneity of pathological progression. Beyond simple qualitative classification, the quantitative SAA kinetic parameter time to threshold (TTT) reflects the rate of α-synuclein seeding aggregation (11), thereby capturing meaningful biological variation in pathological burden comprehensively. A recent longitudinal study demonstrated that baseline TTT predicts cognitive decline in PD, with fast TTT conferring a 2.36-fold increased hazard of cognitive decline (12).

Investigating how SAA kinetic parameters are associated with established AD biomarkers may yield important insights into the biological basis of PD heterogeneity and the potential co-pathologies driving clinical variability. However, whether SAA-derived kinetic parameters, rather than qualitative status, are associated with CSF AD-related biomarkers in PD remains poorly understood. In this study, we examined cross-sectional and longitudinal associations between CSF SAA-derived kinetic measure (TTT) and AD-related biomarkers in a well-documented PD cohort. Furthermore, we evaluated whether a biologically defined PD subtype characterized by concurrent Aβ positivity and fast TTT exhibits a distinct disease trajectory.

## Materials and methods

### Study population

Data used in the preparation of this article were obtained on [2026-10-27] from the Parkinson’s Precision Medicine Initiative (PPMI) database (www.ppmi-info.org/access-data-specimens/download-data), RRID: SCR_006431. PPMI is an ongoing multicentre observational cohort study designed to identify biomarkers of PD progression (13). The PPMI protocol was approved by the institutional review board or ethics committee at each participating site, and all participants provided written informed consent. The present analysis used the PPMI Curated Data Cut (20260810) together with the PPMI biospecimen analysis results for CSF α-synuclein SAA (Projects 155, 237 and 299) and CSF AD-related biomarkers (Projects 125, 159 and 283). We included all participants from the PPMI PD cohort with a primary diagnosis of idiopathic PD.

### Study variables pre-processing

This was a longitudinal cohort study with up to 10 years of follow-up. We extracted demographic, clinical, and CSF biomarker variables for analysis. Demographic variables included age at diagnosis, sex, race, disease duration, family history of PD, years of education, and body mass index (BMI). Clinical variables included Hoehn and Yahr (H&Y) stage as a measure of disease severity, alongside the Movement Disorder Society–Unified Parkinson’s Disease Rating Scale (MDS-UPDRS) Part III motor score, and the Postural Instability and Gait Difficulty (PIGD) score for motor assessment. Cognitive performance was evaluated using the Montreal Cognitive Assessment (MoCA). These non-invasive clinical assessments (H&Y stage, MDS-UPDRS Part III, PIGD scores, and MoCA scores) provided the most complete longitudinal data, enabling us to evaluate clinical progression over up to 10 years of follow-up.

CSF AD-related biomarkers included two panels measured on different platforms: panel 1 comprised Aβ42, phosphorylated tau 181 (p-tau181), and total tau (t-tau) measured with the Roche Elecsys immunoassays (PPMI Projects 125 and 159), and panel 2 comprised Aβ42, Aβ40, and p-tau181 measured in PPMI Project 283. Because absolute concentrations are not comparable across platforms, the two panels were analysed separately. Panel 1 values outside the analytical measuring range are reported as missing in the PPMI curated dataset. To account for the substantial interindividual variability in the absolute concentration of CSF Aβ42 and Aβ40 levels, Aβ positivity was defined as a baseline CSF Aβ42/Aβ40 ratio (Panel 2) of <0.08, based on a previously validated threshold (14, 15). Longitudinal analysis of biomarker data was restricted to a 5-year follow-up period due to a high rate of missing values for AD-related markers beyond 5 years.

We utilized baseline CSF α-synuclein SAA data obtained from three PPMI projects: Project 237 (24-hour assay), Project 155 (150-hour assay), and Project 299 (35-hour assay). Both qualitative and quantitative SAA parameters were extracted to characterize α-synuclein aggregation properties. CSF α-synuclein SAA status was defined as a binary variable indicating the positivity or negativity of α-synuclein aggregates. SAA status was taken from the PPMI curated baseline result; Lewy body-like and multiple system atrophy-like positive results were classified as positive, and inconclusive results were excluded. Quantitative measures of α-synuclein seeding kinetics were derived from TTT among positive SAA results. TTT was defined as the time elapsed before the fluorescence signal exceeded a predefined threshold. TTT values were calculated by averaging replicate measurements from the same sample and visit (three replicates for Projects 155 and 237; three wells for Project 299). When multiple SAA records were available for the same participant and visit, the most recent assay run was retained. Only baseline SAA measurements were used for TTT classification, taken from the assay that determined each participant’s SAA status (Additional file, Table S1). To harmonize the three SAA assays, TTT values were categorized into assay-specific tertiles within each project to account for differences in time scale. The lowest tertile was defined as fast TTT, whereas the middle and highest tertiles were combined as slow TTT (16).

Given our focus on α-synuclein seeding kinetics, PD with co-pathology was defined based on the concurrent status of CSF AD-related biomarkers and SAA kinetic parameters. Specifically, patients exhibiting dual pathology—such as concurrent Aβ positivity and fast TTT—were classified as having a biologically distinct PD subtype with co-pathology.

### Statistical Analysis

Descriptive statistics were summarized as median and interquartile range (IQR) for continuous variables and as counts and percentages for categorical variables. Fisher’s exact test was used to compare categorical variables, and the Mann–Whitney U test was used to compare continuous variables between two groups, including positive versus negative SAA groups and fast vs slow TTT groups.

For the baseline CSF AD-related biomarker analyses, each panel was analysed separately, including only participants with complete baseline data for all three biomarkers of that panel. Biomarkers with skewed distributions (absolute skewness > 0.5, which was reduced by log transformation; Additional file, Figure S1 and Table S2), including p-tau181 and t-tau in panel 1 and all three biomarkers in panel 2, were natural log-transformed, while panel 1 Aβ42 was modelled on its original scale. Logistic regression models were used to evaluate independent associations between TTT and AD-related biomarkers (the fast TTT group as outcome and the slow TTT as reference), adjusted for potential confounders (age at diagnosis, sex, disease duration, APOE ε4 carrier status, MDS-UPDRS Part III motor score and family history of PD). Biomarkers were scaled by their standard deviations, and adjusted odds ratios (ORs) per 1-SD increase in biomarker values and 95% confidence intervals (CIs) were reported.

For the longitudinal biomarker analysis, linear mixed models were used to compare biomarker levels between the fast and slow TTT groups at baseline and at each follow-up visit. Visit was included as a categorical time variable, with baseline as the reference category, together with a TTT group × visit term so that the between-group difference could be estimated separately at each visit. Visits with fewer than 10 participants in either TTT group were not modelled. Models were adjusted for age at diagnosis, sex, disease duration, and family history of PD. Participant-specific random intercepts were included to account for within-participant correlation. Visit-specific differences between TTT groups were reported as adjusted mean differences for panel 1 Aβ42 and as back-transformed geometric mean ratios for the transformed biomarkers, with 95% CIs. P values were adjusted using the Benjamini–Hochberg FDR method separately for each biomarker.

To evaluate longitudinal disease progression within the biologically distinct PD co-pathology subtype, linear mixed models were used to examine changes in four clinical outcomes (H&Y stage, MDS-UPDRS Part III, PIGD scores, and MoCA scores) over time. Specifically, we compared the fast and slow TTT groups within the Aβ-positive subgroup. Models were adjusted for sex, age at diagnosis, disease duration, and family history of PD, with years of education and Apolipoprotein E ε4 (APOE ε4) carrier status included as additional covariates for cognitive outcomes. Follow-up time in years was included as a continuous variable. Participant-specific random intercepts were included to account for within-participant correlation. Differences in progression rates between aggregation groups were evaluated using the aggregation group × time interaction. For each outcome, the estimated annual slopes and between-group differences in slopes were reported as adjusted beta coefficients with 95% CIs. In a supplementary analysis, MoCA trajectories were compared across four groups defined by baseline Aβ status and TTT group, using the same model with a time × Aβ status × TTT group interaction; the three-way interaction was tested with a likelihood-ratio test, and the models were refitted with participant-specific random slopes for time (Additional file, Table S3 and Figure S2).

The significance level was set at p < 0.05. Data processing and statistical analysis were performed using Python (version 3.12.13; Python Software Foundation), with pandas (version 2.2.2) and NumPy (version 2.0.2) for data management, statsmodels (version 0.14.6) for linear mixed-effects modelling (the mixedlm function), and Matplotlib (version 3.10.0) for data visualisation.

## Results

### Baseline demographics and clinical assessments

A total of 931 patients were included in the analysis (panel 1, n = 510; panel 2, n = 890; overlap = 469), of whom 848 (91.1%) were SAA-positive, and 83 (8.9%) were SAA-negative. Among SAA-positive individuals, 296 (34.9%) were classified as fast TTT and 552 (65.1%) as slow TTT.

Comparisons of baseline demographics and clinical assessments among different SAA statuses were summarized in Table 1. Compared with SAA-negative patients, the SAA-positive group was significantly younger at diagnosis and had more years of education. Additionally, SAA-positive patients were more likely to be male, less likely to have a family history of PD, and had higher MoCA scores. SAA-positive patients also had a lower BMI and higher MDS-UPDRS Part III motor scores, whereas there was no significant difference between the SAA-positive and SAA-negative groups regarding race. Furthermore, within the SAA-positive patients, the fast TTT subgroup was younger at diagnosis and included a lower proportion of White participants than the slow TTT subgroup, whereas no significant differences were observed across other baseline variables.

**Table 1:** Comparisons of baseline demographics and clinical assessments among different SAA statuses.

| **Variable** | **Negative SAA** | **Positive SAA** |  |  | **‡p value** |  |
|  | **(n=83)** | **Whole (n=848)** | **Fast TTT (n=296)** | **Slow TTT (n=552)** | **Positive vs. Negative** | **Slow vs. Fast** |
|---|---|---|---|---|---|---|
| Age of diagnosis (years) | 65.6 [60.5,69.6] | 62.1 [54.7,68.4] | 61.4 [53.9,66.9] | 62.7 [55.1,69.0] | <0.001* | 0.019* |
| Education (years) | 15.0 [12.0,17.0] | 16.0 [14.0,18.0] | 16.0 [14.0,18.0] | 16.0 [14.0,18.0] | <0.001* | 0.450 |
| SEX: Male (%) | 41 (49.4%) | 529 (62.4%) | 179 (60.5%) | 350 (63.4%) | 0.025* | 0.414 |
| Family History of PD | 45 (54.2%) | 282 (33.3%) | 87 (29.4%) | 195 (35.3%) | <0.001* | 0.092 |
| Race: White (%) | 78 (94.0%) | 795 (94.3%) | 270 (91.8%) | 525 (95.6%) | 0.806 | 0.029* |
| BMI (kg/m<sup>2</sup>) | 27.5 [24.4,30.9] | 25.8 [23.6,29.2] | 25.4 [23.4,29.1] | 26.0 [23.8,29.3] | 0.004* | 0.202 |
| MoCA Score | 26.0 [24.0,28.0] | 27.0 [26.0,29.0] | 28.0 [26.0,29.0] | 27.0 [26.0,29.0] | <0.001* | 0.372 |
| MDS-UPDRS motor score | 18.0 [14.0,23.0] | 21.0 [15.0,29.0] | 21.0 [15.0,27.0] | 22.0 [15.0,30.0] | 0.002* | 0.214 |

**Abbreviations:** BMI, body mass index; H&Y, Hoehn and Yahr stage; MoCA, Montreal Cognitive Assessment; MDS-UPDRS, Movement Disorder Society–Unified Parkinson’s Disease Rating Scale; TTT, Time to Threshold. Categorical variables were reported as frequency (%); continuous variables were reported as median (interquartile range, IQR).
‡Two groups were compared using Fisher's exact test and Mann–Whitney U test for categorical and continuous variables, respectively.
\* Indicates statistical significance (P < 0.05).

### Univariate comparison of baseline CSF AD-related markers among different SAA status

Overall, SAA-positive patients had significantly lower levels of t-tau and p-tau181 (153.9 vs 168.8 pg/mL; p = 0.041; 12.9 vs 13.6 pg/mL respectively; p = 0.033, panel 1) and Aβ40 (7053.0 vs 7665.0 pg/mL; p = 0.022, panel 2) levels than SAA-negative patients. Among SAA-positive patients, the fast TTT group had significantly lower levels of Aβ42 (757.2 vs 858.7 pg/mL; p < 0.001), p-tau181 (11.6 vs 13.3 pg/mL; p < 0.001), and t-tau (143.7 vs 158.2 pg/mL; p < 0.001) than the slow TTT group in panel 1. Consistently, the fast TTT group also had significantly lower levels of Aβ42 (524.0 vs 620.0 pg/mL; p < 0.001), Aβ40 (6314.5 vs 7367.0 pg/mL; p < 0.001) and p-tau181 (22.2 vs 26.3 pg/mL; p < 0.001) in panel 2 measurements (Table 2 and Figure 1).

**Figure 1.**
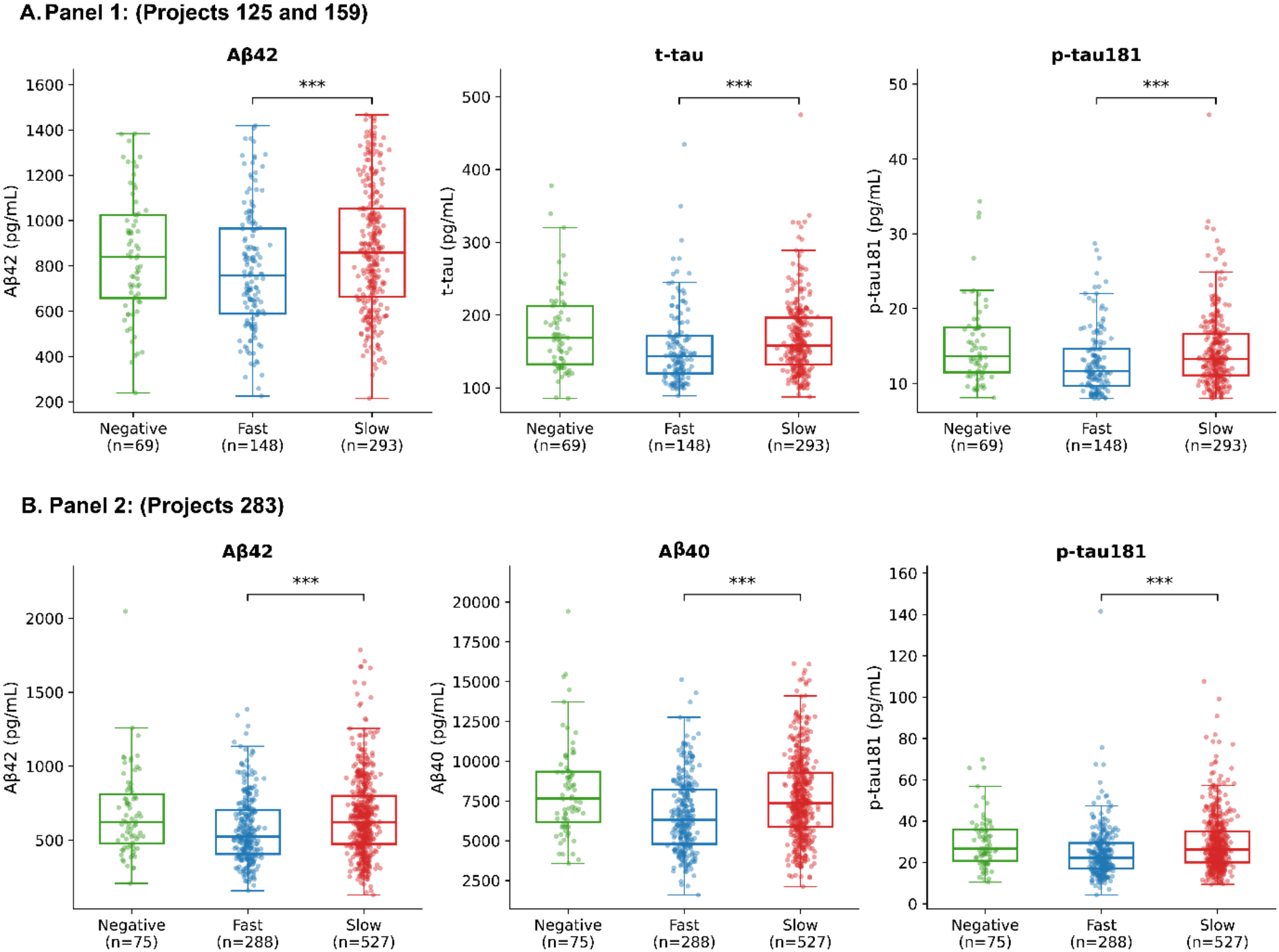
Distribution of CSF biomarkers across SAA status and TTT subgroups. Boxes represent the interquartile range (IQR) of Baseline CSF levels of panel 1 Aβ42, p-tau181, and t-tau (A) and panel 2 Aβ42, Aβ40, and p-tau181 (B) across SAA-negative (green), fast TTT (blue), and slow TTT (red) groups. Horizontal lines within boxes indicate medians, and whiskers extend to 1.5× IQR. Statistical comparisons were performed using the Mann–Whitney U test. Asterisks indicate significant fast-versus-slow TTT differences (* p < 0.05, ** p < 0.01, *** p < 0.001).

**Table 2:**
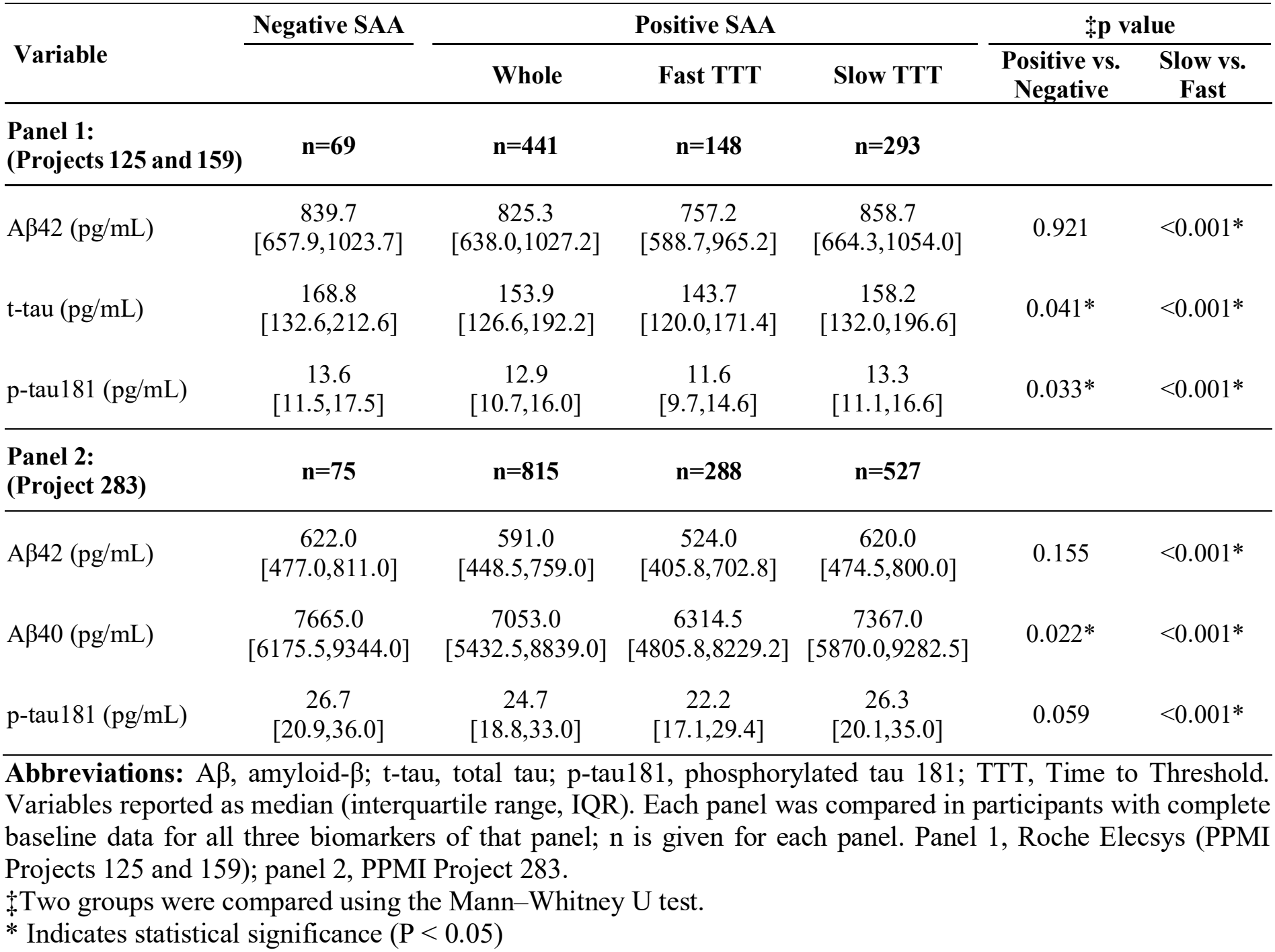
Comparison of baseline CSF AD-related markers among different SAA statuses.

| **Variable** | **Negative SAA** | **Positive SAA** |  |  | **‡p value** |  |
|  |  | **Whole** | **Fast TTT** | **Slow TTT** | **Positive vs. Negative** | **Slow vs. Fast** |
|---|---|---|---|---|---|---|
| **Panel 1:<br>(Projects 125 and 159)** | **n=69** | **n=441** | **n=148** | **n=293** |  |  |
| Aβ42 (pg/mL) | 839.7<br>[657.9,1023.7] | 825.3<br>[638.0,1027.2] | 757.2<br>[588.7,965.2] | 858.7<br>[664.3,1054.0] | 0.921 | <0.001* |
| t-tau (pg/mL) | 168.8<br>[132.6,212.6] | 153.9<br>[126.6,192.2] | 143.7<br>[120.0,171.4] | 158.2<br>[132.0,196.6] | 0.041* | <0.001* |
| p-tau181 (pg/mL) | 13.6<br>[11.5,17.5] | 12.9<br>[10.7,16.0] | 11.6<br>[9.7,14.6] | 13.3<br>[11.1,16.6] | 0.033* | <0.001* |
| **Panel 2:<br>(Project 283)** | **n=75** | **n=815** | **n=288** | **n=527** |  |  |
| Aβ42 (pg/mL) | 622.0<br>[477.0,811.0] | 591.0<br>[448.5,759.0] | 524.0<br>[405.8,702.8] | 620.0<br>[474.5,800.0] | 0.155 | <0.001* |
| Aβ40 (pg/mL) | 7665.0<br>[6175.5,9344.0] | 7053.0<br>[5432.5,8839.0] | 6314.5<br>[4805.8,8229.2] | 7367.0<br>[5870.0,9282.5] | 0.022* | <0.001* |
| p-tau181 (pg/mL) | 26.7<br>[20.9,36.0] | 24.7<br>[18.8,33.0] | 22.2<br>[17.1,29.4] | 26.3<br>[20.1,35.0] | 0.059 | <0.001* |

**Abbreviations:** Aβ, amyloid-β; t-tau, total tau; p-tau181, phosphorylated tau 181; TTT, Time to Threshold. Variables reported as median (interquartile range, IQR). Each panel was compared in participants with complete baseline data for all three biomarkers of that panel; n is given for each panel. Panel 1, Roche Elecsys (PPMI Projects 125 and 159); panel 2, PPMI Project 283.
‡Two groups were compared using the Mann–Whitney U test.
\* Indicates statistical significance (P < 0.05)

### Multivariable associations between CSF AD-related markers and TTT groups

Lower levels of Aβ42 (OR = 0.679, 95% CI: 0.541–0.851; p = 0.0008), t-tau (OR = 0.741, 95% CI: 0.590–0.929; p = 0.0094) and p-tau181 (OR = 0.721, 95% CI: 0.573–0.907; p = 0.0053) in panel 1; and Aβ42 (OR = 0.715, 95% CI: 0.612–0.836; p < 0.0001), Aβ40 (OR = 0.677, 95% CI: 0.579–0.792; p < 0.0001) and p-tau181 (OR = 0.664, 95% CI: 0.561–0.785; p < 0.0001) in panel 2 were significantly associated with the fast TTT group after adjustment for age at diagnosis, sex, disease duration, APOE ε4 carrier status, MDS-UPDRS Part III motor score and family history of PD (Figure 2).

**Figure 2.**
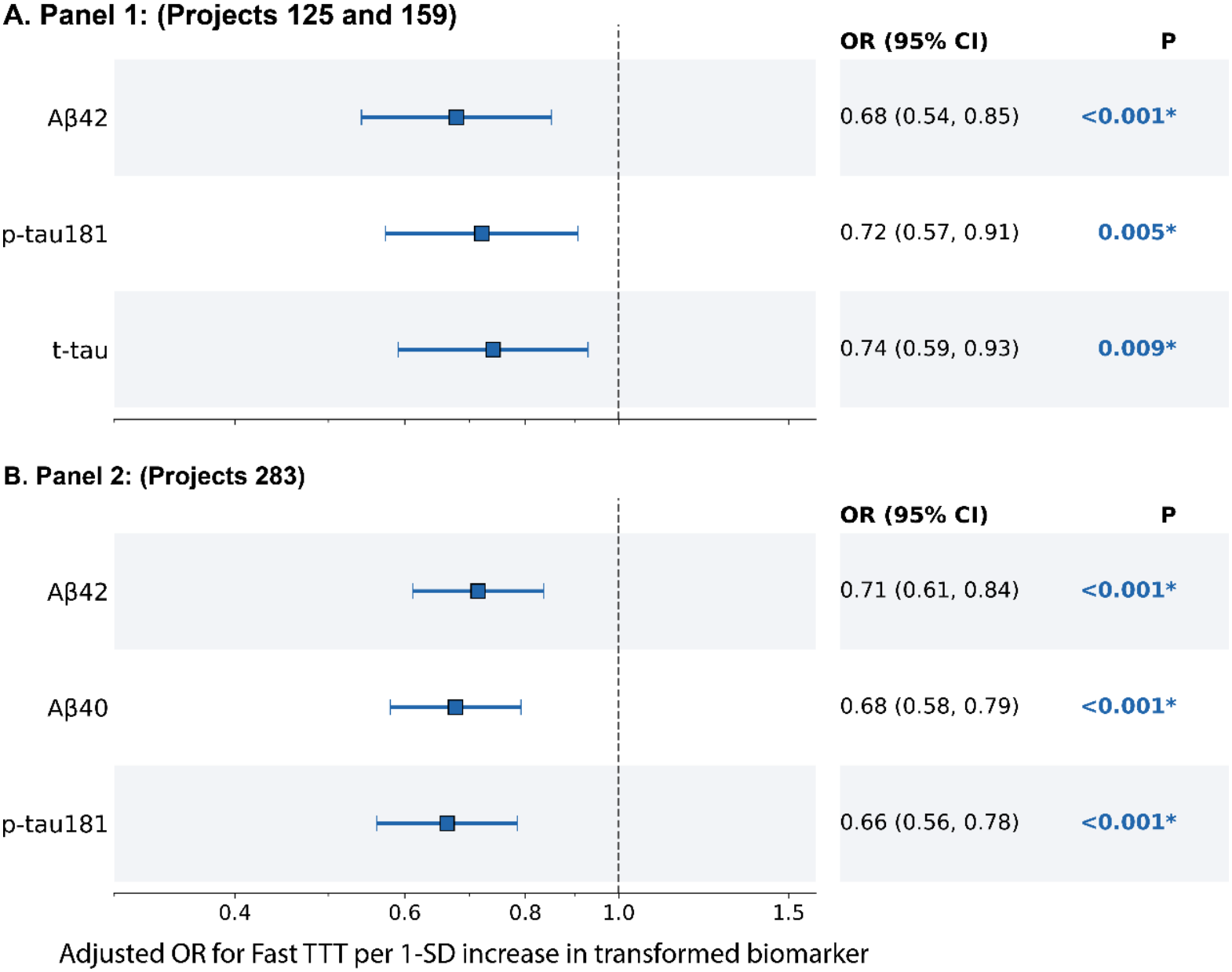
Multivariable associations between CSF biomarkers and fast SAA seeding. Forest plots showing adjusted ORs and 95% CIs for the association between CSF biomarkers and fast versus slow time to threshold (TTT) tertiles, with the slow TTT group as the reference, expressed per standard deviation increase in transformed biomarker values. Results are presented separately for (A) Panel 1 (Projects 125 and 159) and (B) Panel 2 (Project 283). The dashed vertical line indicates an OR of 1.0 (null association). Asterisks (*) indicate statistically significant associations (P < 0.05).

### Longitudinal CSF AD-related Biomarker differences between fast and slow TTT groups

Over the 5-year follow-up, the fast TTT group showed consistently lower adjusted panel 1 Aβ42 levels across all visits, with all pairwise comparisons remaining significant after adjustment for potential confounders and multiple comparison correction. Adjusted panel 2 Aβ42 and Aβ40 levels were also significantly lower in the fast TTT group at baseline, Year 3, and Year 4. For adjusted panel 1 t-tau and p-tau181 levels, significant differences between the fast and slow TTT groups were observed at all visits from baseline through Year 5. For adjusted panel 2 p-tau181 levels, the fast TTT group had significantly lower levels at baseline, Year 3, and Year 4 (Figure 3).

**Figure 3.**
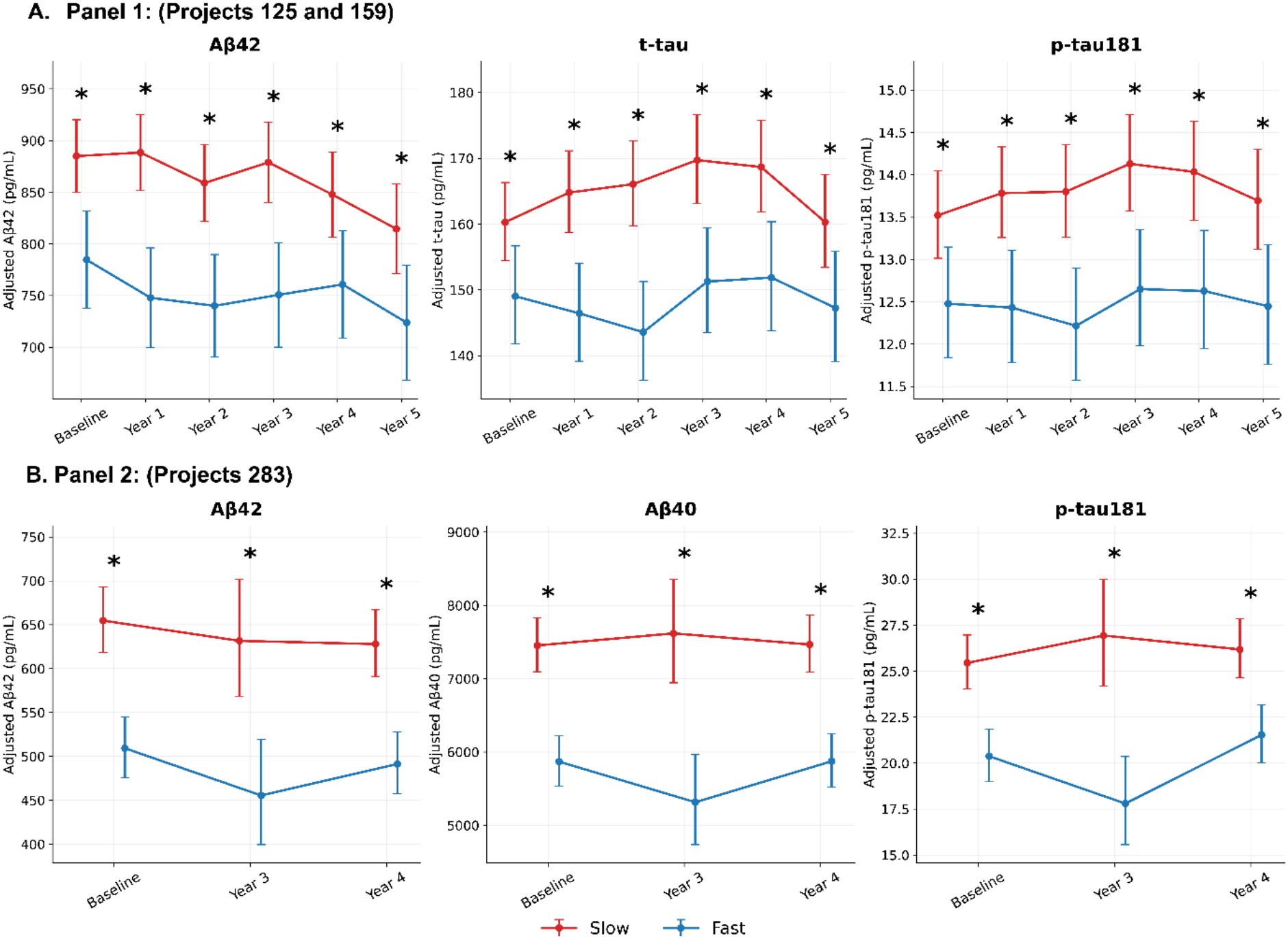
Longitudinal differences of CSF AD-related biomarkers by baseline TTT group. (A) Panel 1 biomarkers; (B) panel 2 biomarkers. Estimates were derived from adjusted visit-categorical linear mixed-effects models with participant-specific random intercepts and back-transformed to the original biomarker scale (except panel 1 Aβ42, modeled on its original scale). Error bars indicate 95% CIs. Asterisks (*) denote fast-versus-slow TTT comparisons that remained significant after within-biomarker Benjamini–Hochberg FDR correction (*q < 0.05).

### Longitudinal Disease Progression in a Biological PD Subtype Characterized by Aβ Positivity and Fast TTT

Driven by the finding of significantly lower Aβ levels in the fast TTT group in both cross-sectional and longitudinal analyses, we defined a specific PD co-pathology subgroup based on concurrent Aβ positivity (15) and fast TTT (16). Among the SAA-positive patients, 181 were classified as Aβ-positive; of these, 57 had fast TTT and 124 had slow TTT. Over up to 10 years of longitudinal follow-up, the subgroup with concurrent Aβ positivity and fast TTT exhibited a significantly steeper annual decline in MoCA scores compared with the Aβ-positive and slow TTT subgroup (−0.34 vs. −0.18 points/year, p = 0.016) after adjustment for age at diagnosis, sex, disease duration, family history of PD, years of education, and APOE ε4 status (Table 3, Figure 4). However, annual rates of change in Hoehn and Yahr stage, MDS-UPDRS motor score, and PIGD score did not differ significantly between the two groups (Table 3, Figure 4). In the four-group model including Aβ-negative participants, the difference in annual MoCA decline between fast and slow TTT was larger among Aβ-positive (−0.16 points/year, p = 0.002) than among Aβ-negative participants (−0.05 points/year, p = 0.011; three-way interaction p = 0.043); this interaction was not significant when participant-specific random slopes were included (p = 0.92) (Additional file, Table S3 and Figure S2).

**Figure 4.**
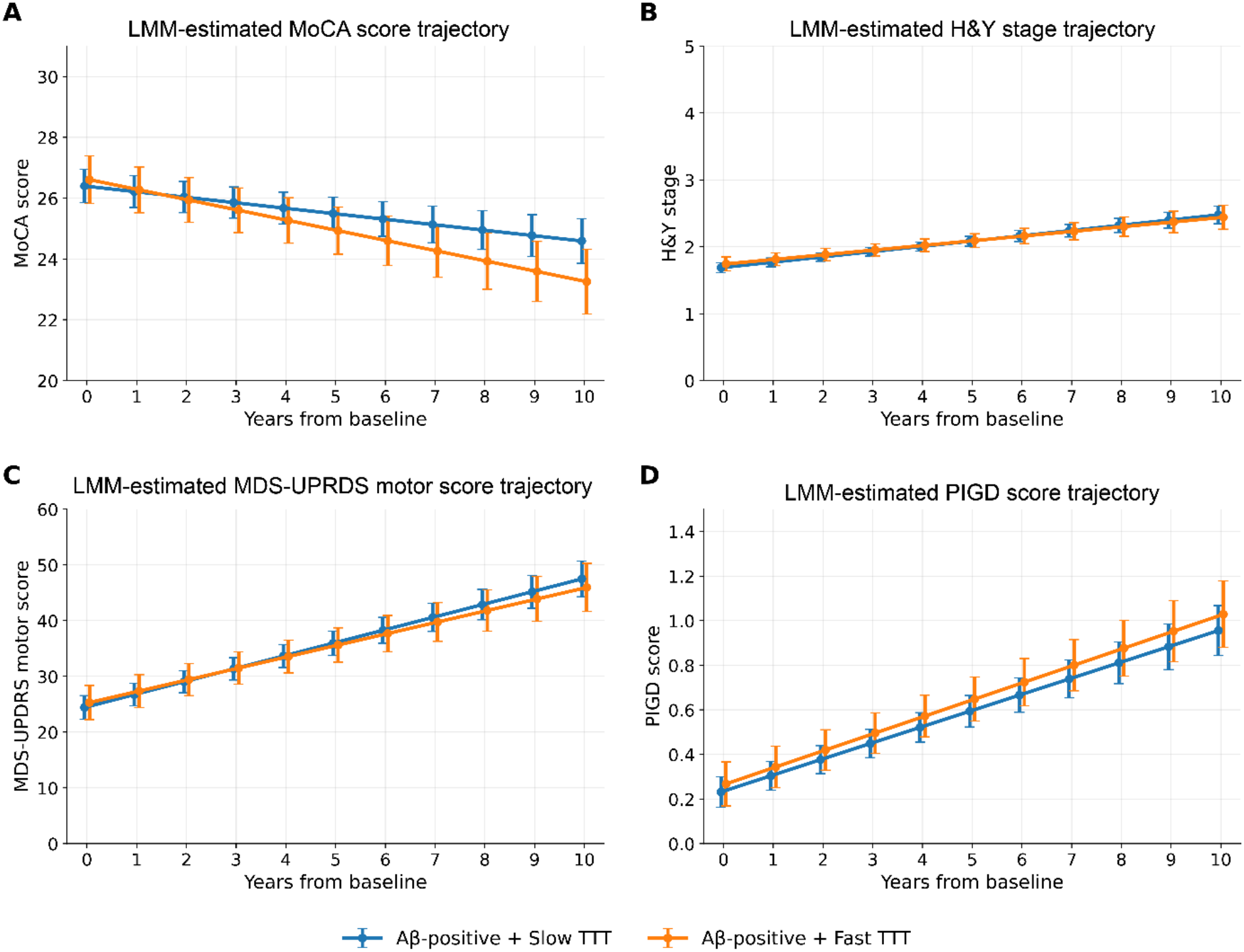
Longitudinal clinical trajectories among Aβ-positive participants by baseline TTT group. Linear mixed model (LMM)–estimated trajectories of (A) Montreal Cognitive Assessment (MoCA) score, (B) Hoehn and Yahr (H&Y) stage, (C) Movement Disorder Society–Unified Parkinson’s Disease Rating Scale (MDS-UPDRS) motor score, and (D) postural instability and gait difficulty (PIGD) score over 10 years of follow-up among Aβ-positive patients with Parkinson’s disease, stratified by baseline SAA time to threshold (TTT) group (fast vs slow). Lines represent model-estimated mean trajectories, and error bars indicate 95% CIs.

**Table 3:** Comparison of Adjusted Longitudinal Clinical Outcome Slopes Between Aβ-Positive Fast and Slow TTT Groups.

| **Longitudinal outcome** | **slope (95% CI)** |  | **P value ‡** |
|  | **Aβ positivity + Fast TTT** | **Aβ positivity + Slow TTT** |  |
|---|---|---|---|
| MoCA score | −0.34 (−0.44, −0.23) | −0.18 (−0.25, −0.11) | 0.016* |
| H&Y stage | 0.07 (0.05, 0.09) | 0.08 (0.06, 0.09) | 0.49 |
| MDS-UPDRS motor score | 2.06 (1.63, 2.49) | 2.31 (1.98, 2.63) | 0.38 |
| PIGD score | 0.08 (0.06, 0.09) | 0.07 (0.06, 0.08) | 0.72 |

**Abbreviations:** Aβ, amyloid-β; CI, confidence interval; H&Y, Hoehn and Yahr; MDS-UPDRS III, Movement Disorder Society–Unified Parkinson’s Disease Rating Scale Part III; MoCA, Montreal Cognitive Assessment; PIGD, postural instability and gait difficulty; TTT, time to threshold.
‡ Corresponds to the time × group interaction
\* Indicates statistical significance (P < 0.05)

## Discussion

To our knowledge, this is the first study to provide longitudinal evidence linking quantitative SAA kinetic parameters with AD-related biomarkers in PD. In this longitudinal cohort study, we demonstrated that among SAA-positive patients with PD, those with fast TTT had significantly lower CSF levels of Aβ42, Aβ40, t-tau, and p-tau181 compared with those with slow TTT. These associations persisted over 5 years of follow-up in two different panels, highlighting a sustained biological relationship between highly pathogenic α-synuclein seeding activity and reduced CSF Aβ levels. Furthermore, we are the first to propose a novel biological PD co-pathology subgroup characterized by dual biomarker abnormalities—specifically, concurrent Aβ positivity and fast TTT—that experienced a significantly steeper decline in MoCA scores than the Aβ-positive and slow TTT group. This finding highlights a potentially distinct biological PD subtype associated with a more aggressive cognitive trajectory over up to 10 years of follow-up.

### Association between fast TTT, AD-related biomarkers and underlying mechanisms

The finding that fast TTT was independently associated with lower levels of Aβ42 and Aβ40 after multivariable adjustment suggests that higher α-synuclein seeding kinetics are linked to greater brain amyloid deposition. Lower levels of CSF Aβ reflect increased cerebral amyloid burden, as CSF Aβ is sequestered into pathological plaques rather than being released into CSF (17). This observation is consistent with prior work demonstrating associations between CSF α-synuclein SAA positivity and greater Aβ plaque burden in AD patients (18). Mechanistically, a mouse model study suggested that Aβ plaques promote endogenous α-synuclein seeding, thereby propagating α-synuclein pathology (4). Our results corroborate these findings by showing that quantitative kinetic measures provide additional discriminative value beyond binary SAA status.

Notably, this study provides the first longitudinal evidence linking AD-related biomarkers to different α-synuclein aggregation rates in patients with PD. Over the 5-year follow-up period, Aβ42 levels remained consistently lower in the fast TTT group across all assessed visits in two different panels, with all pairwise comparisons remaining significant. This persistent difference suggests that the association between fast α-synuclein seeding kinetics and amyloid pathology represents a stable biological trait rather than a transient phenomenon. These findings also align with a previous longitudinal study demonstrating that patients with PD exhibit lower levels of Aβ42 compared with healthy controls over a 3-year follow-up period (19).

The concurrent finding that fast TTT is associated with lower CSF t-tau and p-tau181 levels in our study may seem counterintuitive compared to classic AD profiles. However, this observation is consistent with previous reports demonstrating that a shorter time to threshold (lag phase) in SAA kinetics is associated with lower CSF p-tau181 levels (20), and that early PD patients exhibit lower CSF tau levels (19). Building on these observations, we propose a novel mechanistic hypothesis: The reduction in CSF tau may be driven by intracellular sequestration similar to Aβ. Because highly aggressive α-synuclein (fast TTT) is known to cross-seed and co-deposit with tau in the PD brain (21, 22), unbound tau—which is increased by α-synuclein-induced tubulin destabilization (23) may become trapped within intracellular inclusions, thereby reducing its release into the CSF. Furthermore, aggressive α-synuclein pathology can disrupt normal axonal transport and physiological tau secretion. Alternatively, this profile may reflect an early temporal stage of co-pathology in which amyloid deposition and α-synuclein aggregation are actively accelerating, but the widespread neuronal lysis that typically elevates CSF tau has not yet occurred (24, 25). Collectively, our findings suggest novel mechanistic links between the rate of α-synuclein aggregation and both amyloid deposition and tau sequestration, warranting further investigation in future experimental studies.

### A novel PD co-pathology subgroup and accelerated cognitive decline

A central and novel contribution of this study is the characterization of a potentially distinct biological PD co-pathology subgroup—defined by concurrent Aβ positivity and fast TTT— and the characterization of its longitudinal clinical impact. Notably, despite having similar baseline MoCA scores, PD patients with concurrent Aβ positivity and fast TTT experienced a significantly steeper cognitive decline than the Aβ-positive and slow TTT group over approximately 10 years of follow-up.

This finding builds upon the work of Qiang et al. (10) who demonstrated that the combination of CSF α-synuclein SAA positivity and Aβ42 identifies subgroups at high risk for accelerated cognitive decline in PD. It also advances the longitudinal findings of Brockman et. al. (20), which linked more prominent α-synuclein SAA kinetic profiles to an accelerated development of cognitive impairment within PD patients. Crucially, our study provides the first in vivo longitudinal evidence that integrating quantitative SAA kinetics (fast TTT) with amyloid status in PD patients enables superior prognostic stratification. By demonstrating that the PD subgroup characterized by concurrent Aβ positivity and fast TTT experiences accelerated cognitive decline, we highlight a novel approach to identifying high-risk patients. These findings strongly align with neuropathological evidence showing that coexisting AD pathology in PD correlates with greater neocortical α-synuclein deposition (26) and predicts a shorter motor-to-dementia interval and reduced survival (27).

The identification of this novel biological PD subgroup has profound clinical implications for prognosis and precision medicine. Recent proposals have advocated for biologically defined diagnostic frameworks for neuronal α-synuclein disease (2, 28), reflecting a critical shift toward biomarker-based classification. We demonstrate that α-synuclein and Aβ co-pathology—detectable in vitro via SAA kinetic parameters and amyloid biomarker status— may define a specific biological PD subtype with an aggressive 10-year cognitive trajectory. Implementing this dual-biomarker classification could significantly enhance future clinical trial designs. By enabling targeted patient selection, trials can enrich their cohorts with individuals most likely to exhibit measurable cognitive decline, thereby improving the statistical power and efficiency of disease-modifying interventions.

Several limitations should be acknowledged. First, participants from the PPMI cohort were primarily well-educated white individuals; this limits the generalizability of our findings and warrants further validation in more diverse external cohorts. Second, we relied on CSF measures rather than amyloid PET imaging to confirm brain amyloid pathology. Third, the definition of fast versus slow TTT was based on a tertile classification, which may not capture the full continuous spectrum of seeding kinetics. Furthermore, our analysis utilized baseline SAA kinetics; future studies incorporating longitudinal SAA kinetics and Aβ measurements are needed to further validate this biological PD subtype. Fourth, the relatively small sample size of the Aβ-positive and fast TTT subgroup necessitates replication in updated cohorts with larger sample sizes.

## Conclusion

PD patients with fast α-synuclein seed activity had significantly lower levels of CSF Aβ and tau-related biomarkers, and this association persisted longitudinally over 5 years, raising the possibility of a novel mechanistic link between rapid α-synuclein aggregation, amyloid deposition, and intracellular tau sequestration, warranting further investigation in future experimental studies. Furthermore, we identified a potentially distinct biological PD subtype characterized by concurrent Aβ reduction and fast α-synuclein SAA kinetics that is associated with accelerated cognitive decline over 10 years of follow-up. These findings support the utility of combining SAA kinetic parameters with AD-related biomarkers for prognostic stratification in PD and provide a foundation for future precision-medicine approaches targeting co-pathology in neurodegenerative disease.

## Ethics approval and consent to participate

The PPMI study protocol was approved by the institutional review board or ethics committee at each participating site, and all participants provided written informed consent. The present study was a secondary analysis of existing PPMI data.

## Consent for publication

Not applicable.

## Availability of data and materials

Data used in the preparation of this article were obtained on [2026-10-27] from the Parkinson’s Precision Medicine Initiative (PPMI) database (https://www.ppmi-info.org/access-data-specimens/download-data), RRID:SCR_006431. For up-to-date information on the study, visit http://www.ppmi-info.org. PPMI data are available to qualified researchers upon application and subject to the PPMI Data Use Agreement; individual-level data cannot be redistributed by the authors.

## Authors’ contributions

XD and BX designed the study. MZ curated and analysed the data and produced the figures. XD, BX and MZ interpreted the findings and drafted the manuscript. SES provided statistical supervision. BX, JHN, SZ, ANSL, LCST, and EKT contributed to the interpretation of the findings and critically revised the manuscript for important intellectual content. XD and MZ directly accessed and verified the underlying data. All authors reviewed and approved the final manuscript and accept responsibility for the decision to submit the manuscript for publication.

## Acknowledgements

PPMI – a public-private partnership – is funded by the Michael J. Fox Foundation for Parkinson’s Research and funding partners, including AbbVie, Alamar Biosciences, Aligning Science Across Parkinson’s (ASAP), Arrowhead Pharma, Arvinas, AskBio, BIAL, BioArctic, Biohaven, BlueRock Therapeutics, Bristol Myers Squibb, Calico Labs, Capsida Biotherapeutics, Critical Path Institute, DaCapo Brainscience, Denali, Edmond J. Safra Foundation, Eli Lilly, Gain Therapeutics, GE Healthcare, Genentech, GSK, Insitro, Johnson & Johnson Innovative Medicine, Lundbeck, Merck, Neumora, Neuron23, Novartis, Olink, Regeneron, Roche, Sanofi, Tenvie, UCB, Vanqua Bio, Voyager Therapeutics, The Weston Family Foundation.

## List of abbreviations

AD: Alzheimer’s disease
APOE ε4: Apolipoprotein E ε4 allele
Aβ: Amyloid-β
Aβ40: Amyloid-β 40
Aβ42: Amyloid-β 42
α-synuclein: Alpha-synuclein
BMI: Body mass index
CI: Confidence interval
CSF: Cerebrospinal fluid
FDR: False discovery rate
H&Y: Hoehn and Yahr
IQR: Interquartile range
LMM: Linear mixed-effects model
MDS-UPDRS: Movement Disorder Society–Unified Parkinson’s Disease Rating Scale
MoCA: Montreal Cognitive Assessment
OR: Odds ratio
PD: Parkinson’s disease
PIGD: Postural instability and gait difficulty
PPMI: Parkinson’s Progression Markers Initiative
p-tau181: Phosphorylated tau 181
SAA: Seed amplification assay
SD: Standard deviation
t-tau: Total tau
TTT: Time to threshold

