## Additional file for "Fast α-synuclein seeding kinetics and amyloid-β co-pathology predict accelerated cognitive decline in Parkinson’s Disease: A Cross-Sectional and Longitudinal Analysis"

*CSF α-synuclein seeding kinetics and AD-related biomarkers in Parkinson's disease (PPMI)*

**Contents**

Table S1. Verification of baseline TTT measurements and assay-specific tertile cut-offs

Figure S1. Baseline distributions of CSF biomarkers on the raw and natural-log scales

Table S2. Skewness of baseline CSF biomarkers and the scale used in the analyses

Table S3. MoCA trajectories by baseline amyloid status and TTT group (four-group model)

Figure S2. Adjusted MoCA trajectories by baseline amyloid status and TTT group

**Baseline TTT measurements**

**Table S1. Verification of baseline TTT measurements and assay-specific tertile cut-offs**

| **Assay** | **Participants with BL TTT** | **Sample visit label** | **Repeated BL runs*** | **SAA+ used for tertiles** | **Fast TTT (h)** | **Slow TTT (h)** |
| --- | --- | --- | --- | --- | --- | --- |
| Project 155 (150-h assay) | 407 | BL n=407 | 7 | 397 | ≤59.76 | >59.76 |
| Project 237 (24-h assay) | 746 | BL n=746 | 15 | 710 | ≤9.21 | >9.21 |
| Project 299 (35-h assay) | 78 | SC n=55, BL n=23 | 3 | 78 | ≤8.80 | >8.80 |

TTT was taken from the assay that determined each participant's curated baseline SAA status. For Projects 155 and 237 all samples were labelled BL; for Project 299 baseline CSF was labelled BL or SC (screening), no participant had both, and follow-up samples were not used. The curated SAA status agreed with the source-file status of the same baseline run for all positive and negative participants with a source record. TTT is the mean of three replicates (Projects 155/237) or three wells (Project 299). Tertiles were computed within each assay among SAA-positive participants; the lowest tertile was classified as fast TTT. *Latest run date retained.

**Distribution of baseline CSF biomarkers**

**Figure S1. Baseline distributions of CSF biomarkers on the raw and natural-log scales**

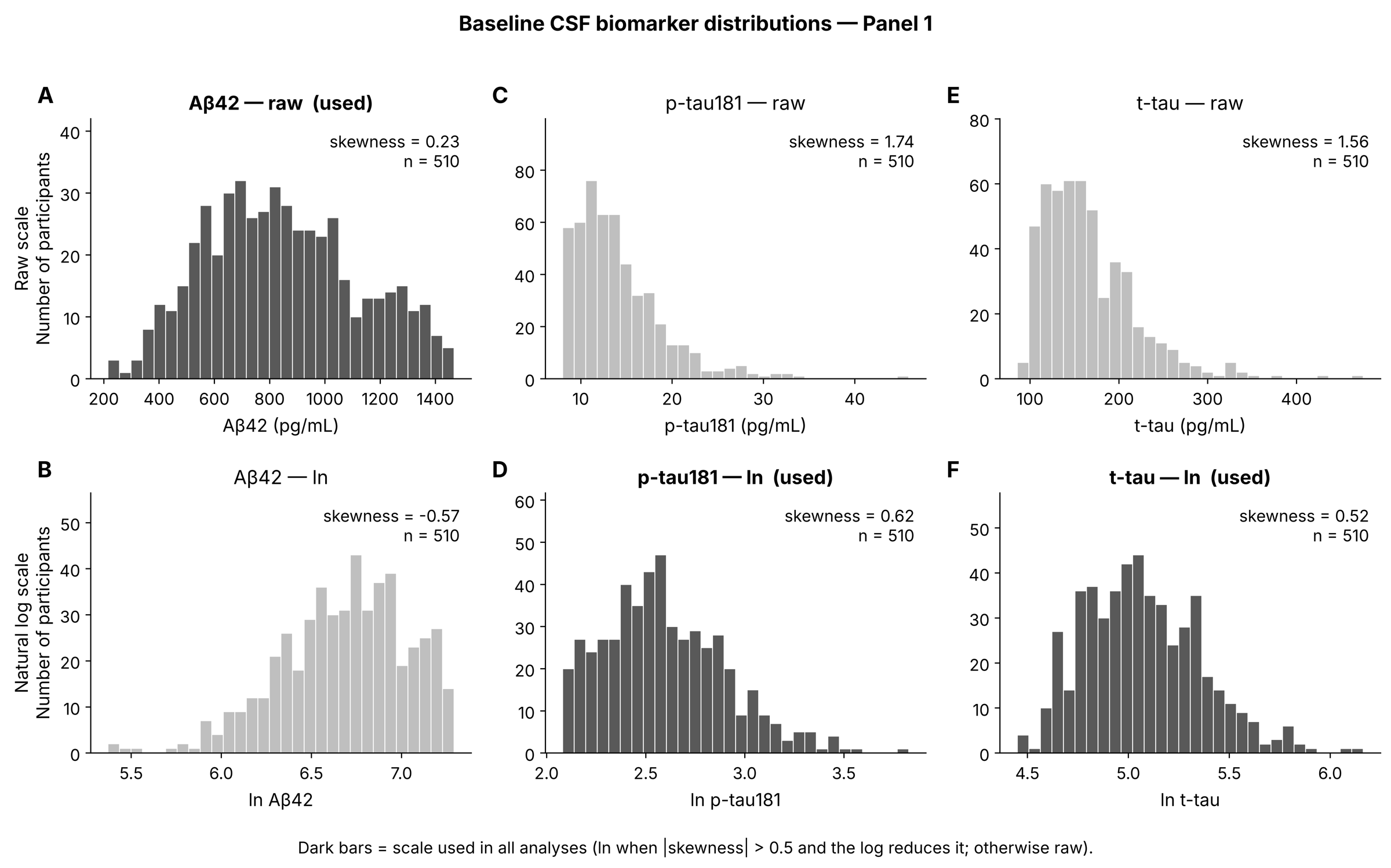

*Panel 1 — Roche Elecsys (PPMI Projects 125 and 159)*

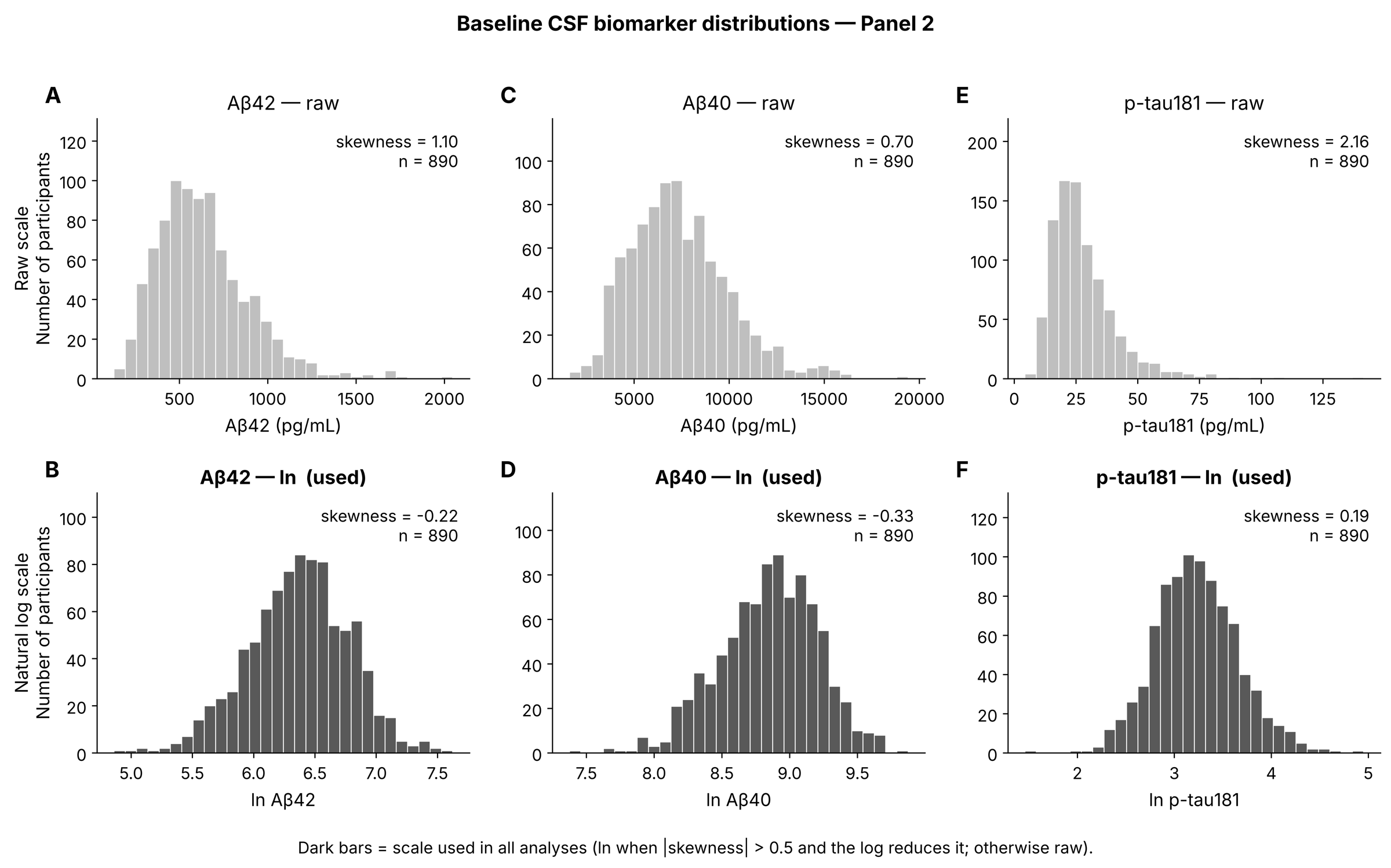

*Panel 2 — PPMI Project 283*

Upper rows show the raw scale and lower rows the natural-log scale. Dark bars indicate the scale used in all analyses: the natural logarithm was applied when the absolute skewness exceeded 0.5 and was reduced by the transformation; otherwise, the raw scale was kept.

**Table S2. Skewness of baseline CSF biomarkers and the scale used in the analyses**

| **Panel** | **Biomarker** | **n** | **Skewness, raw** | **Skewness, ln** | **Scale used** |
| --- | --- | --- | --- | --- | --- |
| Panel 1 | Aβ42 | 510 | 0.23 | −0.57 | Raw |
| Panel 1 | p-tau181 | 510 | 1.74 | 0.62 | Natural log |
| Panel 1 | t-tau | 510 | 1.56 | 0.52 | Natural log |
| Panel 2 | Aβ42 | 890 | 1.10 | −0.22 | Natural log |
| Panel 2 | Aβ40 | 890 | 0.70 | −0.33 | Natural log |
| Panel 2 | p-tau181 | 890 | 2.16 | 0.19 | Natural log |

Shapiro–Wilk tests rejected normality on both scales for all biomarkers (n = 510–890); the linear models assume normality of residuals rather than of the biomarkers themselves.

**MoCA trajectories by baseline amyloid status and TTT group**

**Table S3. MoCA trajectories by baseline amyloid status and TTT group (four-group model)**

| **Estimate** | **Random intercept, β (95% CI); p** | **Random slope, β (95% CI); p** |
| --- | --- | --- |
| Annual MoCA slope: Aβ− / Slow (n = 383) | −0.05 (−0.08, −0.03); <0.001* |  |
| Annual MoCA slope: Aβ− / Fast (n = 224) | −0.10 (−0.13, −0.07); <0.001* |  |
| Annual MoCA slope: Aβ+ / Slow (n = 112) | −0.18 (−0.23, −0.12); <0.001* |  |
| Annual MoCA slope: Aβ+ / Fast (n = 53) | −0.33 (−0.42, −0.25); <0.001* |  |
| Slope difference: Fast vs Slow \| Aβ− | −0.05 (−0.08, −0.01); 0.011* | −0.07 (−0.15, 0.02); 0.112 |
| Slope difference: Fast vs Slow \| Aβ+ | −0.16 (−0.26, −0.06); 0.002* | −0.08 (−0.27, 0.11); 0.426 |
| Slope difference: Aβ+ vs Aβ− \| Slow | −0.12 (−0.18, −0.06); <0.001* | −0.24 (−0.37, −0.12); <0.001* |
| Slope difference: Aβ+ vs Aβ− \| Fast | −0.23 (−0.32, −0.14); <0.001* | −0.25 (−0.42, −0.08); 0.004* |
| Slope difference: Three-way interaction | −0.11 (−0.22, −0.00); 0.043* | −0.01 (−0.22, 0.20); 0.921 |
| Likelihood-ratio test of the three-way interaction | χ² = 4.08, df = 1; 0.043* | 0.921 |

Linear mixed model: MoCA ~ time × amyloid × TTT group + covariates (age at diagnosis, baseline disease duration, years of education, sex, family history of PD, APOE ε4 carrier status), maximum likelihood, same data and settings as Table 3 (all available follow-up; at least two MoCA assessments). Aβ positivity: panel 2 (Project 283) Aβ42/Aβ40 < 0.08. The two-group model in Table 3 is reproduced exactly within this data set. * p < 0.05.

**Figure S2. Adjusted MoCA trajectories by baseline amyloid status and TTT group**

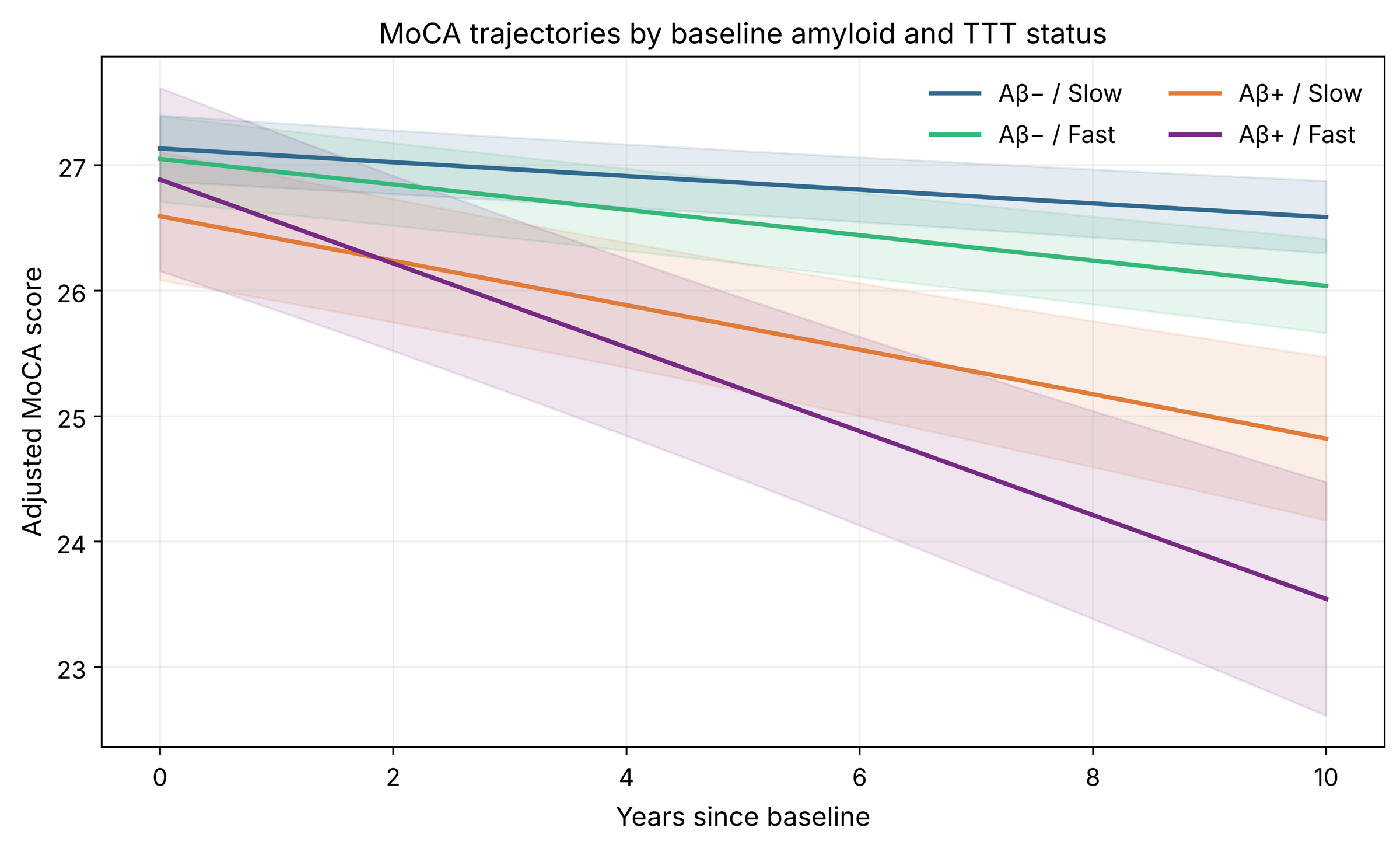

Fixed-effect estimates from the four-group model with 95% confidence bands; continuous covariates at their mean and sex and family history at their observed proportions.
